# Clinician Perspectives on Neonatal Resuscitation Training in Australia and New Zealand: A Cross-Sectional Survey

**DOI:** 10.64898/2026.12.17.26370809

**Authors:** Stephanie Morakeas, Nicholas Williams, Marta Thio, Mark Tracy

## Abstract

**Background:** Neonatal resuscitation training is essential for preparing clinicians with the knowledge and skills required to support newborns requiring intervention at birth. Significant variation in neonatal resuscitation training exists across Australia, but participating clinicians’ perspectives are poorly understood. We surveyed clinicians in Australia and New Zealand (ANZ) to evaluate experiences of neonatal resuscitation training and identify opportunities for improvement.

**Methods:** This cross-sectional survey was distributed to clinicians (doctors, nurses, midwives) who receive neonatal resuscitation training in ANZ. The questionnaire explored clinicians’ experiences and perspectives on neonatal resuscitation training programmes.

**Results:** Responses were received from 322 participants (Australia 94.7% and New Zealand 5.3%), including nursing (50.9%), midwifery (23.9%), nursing and midwifery (0.6%), senior medical senior (18.6%) and junior medical (5.9%). Most participants reported that existing neonatal resuscitation training adequately prepared them for clinical practice, although perceived preparedness varied by resuscitation skill. Clinical workload (31.1%), long course wait times (18.9%) and lack of protected study time (17.7%) were common barriers to training participation. Current training programmes were rated ‘very good’ or ‘excellent’ by 72.7% of respondent. Suggested improvements included more frequent training (37.9%), additional scenarios relevant to practice (33.5%) and increased hands-on training opportunities (27.6%). 85.7% supported the introduction of a standardised national training programme.

**Conclusions:** While clinicians in Australia and New Zealand generally felt well prepared to perform neonatal resuscitation, considerable variation in training delivery and participation exist. Barriers to participation and strong support for national standardisation highlight opportunities to improve the consistency, accessibility and effectiveness of neonatal resuscitation education.

- **What is already known on this topic** The Australian and New Zealand Committee on Resuscitation (ANZCOR) recommends neonatal resuscitation training for all personnel attending births. However, training programmes and delivery practices vary across healthcare institutions.
- **What this study adds – *summarise what we now know as a result of this study that we did not know before*** Most clinicians in Australia and New Zealand reported positive training experiences and felt well prepared for clinical practice. Despite these discrepancies between recommended, required and desired training frequency were identified, with many clinicians favouring more frequent and practical focused training.
- **How this study might affect research, practice or policy – *summarise the implications of this study*** Study fundings may inform future neonatal resuscitation education polices by supporting greater national consistency, improved training accessibility and more frequent opportunities for practical skills development.

## Introduction

Neonatal resuscitation is an essential competency for clinicians working in birthing and newborn care settings. Approximately 85% of infants breathe spontaneously at birth, 10% receive basic support such as drying and stimulation and 2-6% of newborns receive more advanced intervention including positive pressure ventilation.^1-4^ The availability of clinicians who are appropriately trained and experienced in neonatal resuscitation is therefore critical and has been associated with improved early neonatal and perinatal outcomes, including reduced mortality.^5 6^

The Australian and New Zealand Committee on Resuscitation (ANZCOR) recommends that all personnel who attend births be trained in neonatal resuscitation skills. Both international and local guidelines recommend that clinicians undertake neonatal resuscitation training at least annually, with some advocating more frequent training to maintain clinical competency and mitigate skill decay.^7-9^ Adherence to these recommended training intervals is not always feasible due to workforce, logistical and resource constraints.^10^

Maintaining competency in neonatal resuscitation is challenging, particularly for clinicians who have limited opportunities to practise advance resuscitation skills in clinical settings.^11^ Consequently, neonatal resuscitation training programmes have evolved to incorporate didactic teaching, practical skills training, and simulation-based education with objective feedback devices.^12 13^ Blended learning approaches have been associated with improved knowledge retention and skill acquisition.^12-14^

In Australia and New Zealand, neonatal resuscitation practice is guided by ANZCOR neonatal resuscitation guidelines. These are developed by the Australian Resuscitation Council (ARC) and the New Zealand Resuscitation Council (NZRC) using evidence reviews conducted by International Liaison Committee on Resuscitation (ILCOR) and adapted to the local healthcare context.^15 16^ They aim to improve resuscitation outcomes by promoting consistent, evidence-based resuscitation practice and education.

While clinical practice and education guidelines exist, implementing these recommendations can be challenging for healthcare facilities. The NZRC provides a nationally recognised Newborn Life Support (NLS) course along with instructor training and accreditation pathways.^16^ In contrast, the ARC publishes guidelines and educational resources but does not endorse a dedicated newborn resuscitation training programme or neonatal instructor accreditation pathway.^15^ Australian healthcare facilities utilise a variety of local and international newborn resuscitation training programmes. The majority use the neonatal resuscitation training program Neoresus, but approximately 30% of facilities report participation in multiple programmes.^10^

To better understand current neonatal resuscitation education practices across Australia, we recently conducted a national survey of educators/clinician representatives from Australian public healthcare services. While the survey provided insight into organisational training delivery and perspectives on opportunities for national standardisation, less is known about clinicians’ experiences of these programmes.

Ensuring training is perceived by trainees as relevant, accessible and effective is important for maintaining engagement with training programmes and supporting the translation of knowledge and skills into clinical practice. This may be particularly challenging in rural and non-tertiary hospitals where staffing constraints, limited exposure to neonatal emergencies and difficulties accessing regular training opportunities can affect both workforce preparedness and confidence in resuscitation skills. A survey conducted in 2006 in Australia (NSW and ACT) found that one-third of health personnel in rural or urban non-tertiary hospitals were inadequately trained in neonatal resuscitation with most reporting low confidence in their resuscitation abilities.^17^

Contemporary evidence describing clinicians’ experiences of neonatal resuscitation training across Australia and New Zealand remains limited. Understanding clinicians’ perspectives may help inform future educational strategies and support efforts to improve the consistency, accessible and clinical relevance of neonatal resuscitation training. The aim of this study was to investigate clinicians’ experiences of neonatal resuscitation training across Australian and New Zealand, including training delivery characteristics, perceived preparedness following training, barriers to participation and opportunities for improvement.

## Methods

### Study Design

A cross-sectional survey was conducted to investigate the experiences of clinicians receiving neonatal resuscitation training in Australia and New Zealand. A 26-item questionnaire was developed in REDCap (Research Electronic Data Capture, University of Sydney). The questionnaire consisted of four sections containing multiple-choice, multi-select and open-ended questions (Supplementary Appendix 1). An expert multidisciplinary panel consisting of neonatologists, nurse practitioners and nurse educators were involved in the development, review and pretesting of the survey.

### Participants

Participants were healthcare professionals trained in neonatal resuscitation working in Australian and New Zealand healthcare facilities, including medical, nursing and midwifery staff. The maternity/neonatal service level of participants healthcare facilities were categorised in Australia according to the NSW maternity service capability framework due to a lack of a national service level classification and in New Zealand according to the national service level classification.^18 19^

### Data collection

The questionnaire was distributed to individual clinicians via partnering professional organisations who distributed the REDCap survey link to their members via email. These professional organisations include Perinatal Society of Australia and New Zealand (PSANZ), Australian College of Neonatal Nurses (ACNN), The Royal Australasian College of Physicians (RACP) and Women’s and Children’s Healthcare Australasia (WCHA).

Participants were given one month to complete the survey and received reminders at 2 weeks and a few days before the month ended. Participants were required to provide responses based on the most recent neonatal resuscitation training they had attended. Participation was not incentivised. Responses were anonymous. As the survey was distributed via an open survey link it was not possible to prevent multiple submissions.

### Outcomes

The primary outcomes were characteristics of neonatal resuscitation training delivery and clinicians’ preparedness to perform skills clinically following training. Secondary outcomes included clinicians’ satisfaction with current training, perspectives on training frequency, barriers to participation and identification of opportunities to improve neonatal resuscitation education.

### Sample Size

As this was an exploratory national survey a formal sample size calculation was not used to determine recruitment targets. Survey distribution was maximised through professional organisations and healthcare networks to obtain the broadest possible representation of clinicians involved in neonatal resuscitation training.

### Statistical Analysis

Data were exported from REDCap into StataMP (v.18) for descriptive statistical analysis. Categorical variables were summarised using frequencies and percentages. Free-text responses were analysed using inductive content analysis to identify common themes related to training practices and perceived needs for national standardisation. To simplify reporting New Zealand participants service levels were converted to the Australian service level classification system used. To further simplify reporting service levels were grouped as tertiary (maternity/neonatal services level ≥ 5) or non-tertiary (maternity/neonatal services level ≤ 4). Survey reporting followed the CROSS checklist.

## Results

### General Characteristics

A total of 322 survey responses were received, comprising 305 (94.7%) from Australia and 17 (5.3%) from New Zealand. Two respondents did not provide information regarding their state or territory of practice in Australia. As all remaining survey questions were completed, these responses were included in the analysis. Participant demographics are summarised in Table 1.

**Table 1:** Participant demographics.

| **Participants (n=322)** | **Number (%)** |
|---|---|
| **Country** |  |
| Australia | 305 (94.7%) |
| New Zealand | 17 (5.3%) |
| **Australian State** |  |
| QLD | 117 (38.4%) |
| NSW | 49 (16.1%) |
| VIC | 61 (20.0%) |
| WA | 14 (4.6%) |
| SA | 25 (8.2%) |
| TAS | 20 (6.6%) |
| NT | 3 (1.0%) |
| ACT | 14 (4.6%) |
| Incomplete | 2 (0.7%) |
| **Neonatal Service Level** <sup>1</sup>\* |  |
| Level 1 (No planned maternity/neonatal service) | 8 (2.5%) |
| Level 2 (newborns >=37 weeks) | 18 (5.6%) |
| Level 3 (newborns >=34 weeks) | 24 (7.5%) |
| Level 4 (newborns >=32 weeks) | 86 (26.7%) |
| Level 5 (intensive care for critically ill newborns including extreme preterm infants) | 86 (26.7%) |
| Level 6 (neonatal surgical and medical subspeciality services) | 131 (40.7%) |
| Uncertain | 5 (1.6%) |
| **Role** |  |
| Senior Medical Staff | 60 (18.6%) |
| Junior Medical Staff | 19 (5.9%) |
| Nursing Staff | 164 (50.9%) |
| Midwifery Staff | 77 (23.9%) |
| Nursing and Midwifery | 2 (0.6%) |

\*Multiple answers were allowed as some clinicians work across multiple units.
<sup>1</sup>NSW Ministry of Health. NSW Health Guide to Role Delineation of Clinical Services. 2024.

### Training Requirements and Delivery

Accreditation in neonatal resuscitation was required at 290 (90.1%) of respondents’ workplace. While 264 (82.0%) reported that their training frequency met institutional requirements, only 177 (55%) reported completing training at the annual or more frequent training intervals recommended by ANZCOR with 151 (46.9%) of respondents valuing more frequent training intervals. Most training programmes were 4-8 hours in duration (n=202, 62.7%), required pre-course preparation and involved multidisciplinary participants and facilitators. Training requirements, characteristics and programmes are summaries in Table 2. Of all described programmes, New Zealand participants reported participation in NZRC NLS (13, 76.5%), NZRC NALS (3, 17.6%) and NRP (1, 5.9%).

**Table 2:** Characteristics of Neonatal Resuscitation Training.

| **Participants (n=322)** | **Number (%)** |
|---|---|
| **Training Programme Last Attended** |  |
| NeoResus | 183 (56.8%) |
| NRP – Neonatal Resuscitation Program | 12 (3.7%) |
| NLS – Newborn Life Support Training | 20 (6.2%) |
| NALS – Neonatal Advanced Life Support | 62 (19.3%) |
| New Zealand Resuscitation Council NLS – Newborn Life Support Training | 13 (4.0%) |
| New Zealand Resuscitation Council NALS – Neonatal Advanced Life Support | 3 (0.9%) |
| Resus4Kids neopuff training | 2 (0.6%) |
| Other (included internally developed programmes, self-directed learning, adult courses and unsure) | 27 (8.4%) |
| **Training Accreditation Requirement** |  |
| Yes | 290 (90.1%) |
| No | 18 (5.6%) |
| Unsure | 14 (4.3%) |
| **Training Frequency** |  |
| More than once yearly | 35 (10.9%) |
| Yearly | 142 (44.1%) |
| Every 2 years | 84 (26.1%) |
| Every 3 years | 15 (4.7%) |
| As required | 16 (5.0%) |
| No official requirement | 30 (9.3%) |
| **Does Training Frequency Match Institution Requirements** |  |
| Yes | 264 (82.0%) |
| No | 31 (9.6%) |
| Unsure | 27 (8.4%) |
| **Would Value More Frequent Training** |  |
| Yes | 151 (46.9) |
| No | 113 (35.1%) |
| Unsure | 58 (18.0%) |
| **Length of face-to-face Training** |  |
| < 1 hr | 34 (10.6%) |
| 1-4 hrs | 79 (24.5%) |
| 4-8 hrs | 202 (62.7%) |
| Other | 7 (2.2%) |
| **Pre-course work required** |  |
| Yes | 284 (88.2%) |
| No | 28 (8.7%) |
| Unsure | 10 (3.1%) |
| **Training Facilitators** |  |
| Doctors/Nurse Practitioners | 28 (8.7%) |
| Nurses/Midwives | 75 (23.3%) |
| Both | 210 (65.2%) |
| Other | 9 (2.8%) |
| **Training Attendees** |  |
| Doctors/Nurse Practitioners | 12 (3.7%) |
| Nurses/Midwives | 51 (15.8%) |
| Both | 256 (79.5%) |
| Other | 3 (0.9%) |

### Clinicians’ Preparedness and Perceptions

Nearly three-quarters of respondents (234, 72.7%) rated their preparedness to perform neonatal resuscitation following as ‘very good’ or ‘excellent’, with 65 (20.1%) as ‘good’ and 23 (7.1%) as ‘fair’ or ‘poor’.

Overall, 286 (88.8%) respondents had performed neonatal resuscitation within the preceding two years, including 184 (88.0%) respondents from tertiary settings and 102 (90.3%) from non-tertiary settings.

Respondents who had performed neonatal resuscitation skills clinically were asked whether their training had prepared them to perform these skills in clinical practice. Perceived preparedness for individual resuscitation skill is presented in Figure 1.

**Figure 1:**
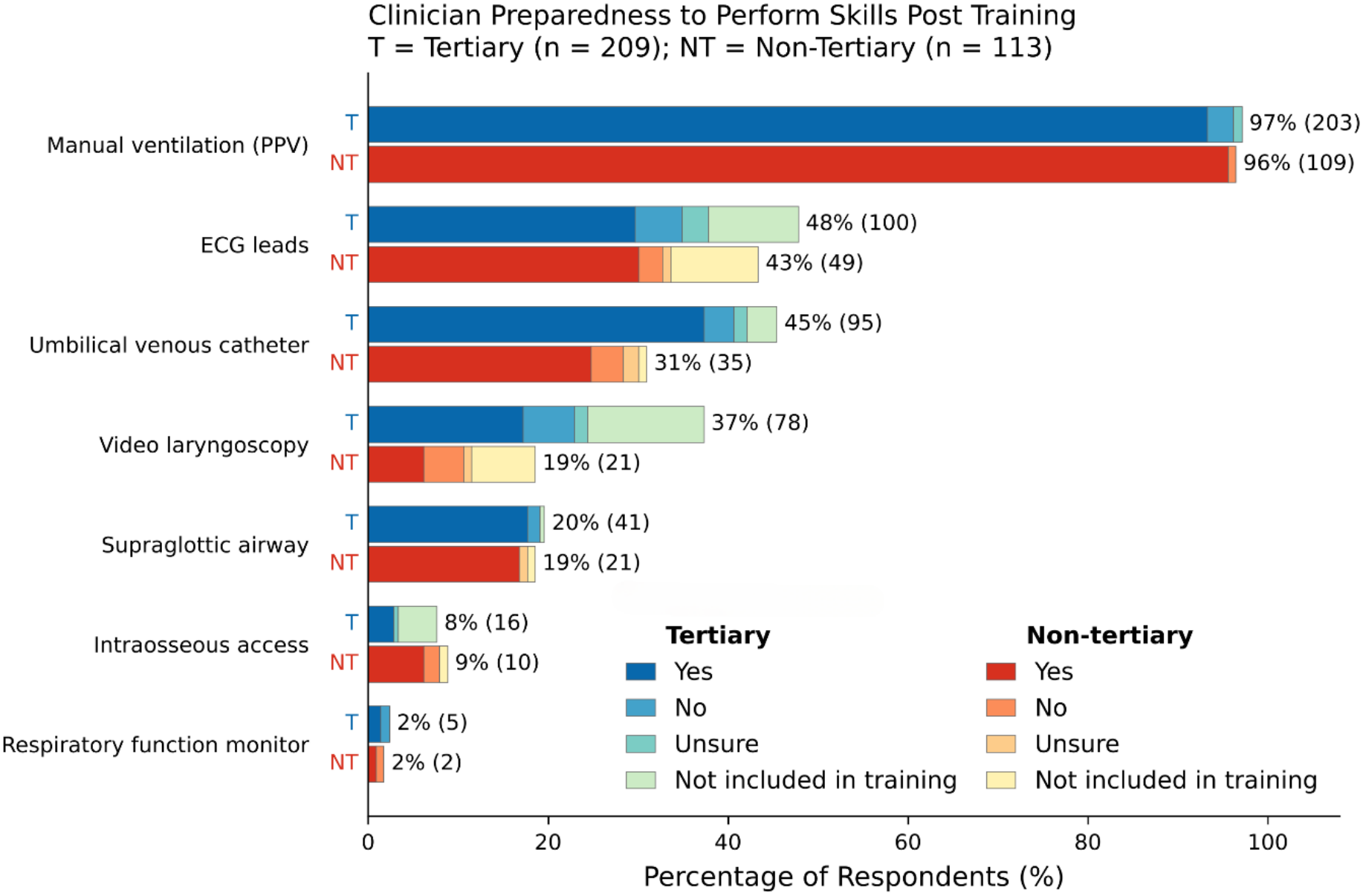
Clinician’s perceptions of how well neonatal resuscitation training prepared them to perform resuscitation skills in clinical practice.

All respondents were asked about the manual ventilation device used in their clinical practice environment. The most commonly reported device was the T-piece resuscitator (n=312, 97.2%), followed by a self-inflating bag (n=62, 19.3%), flow-inflating bag/anaesthesia bag (n=38, 11.8%) and other device (n=3, 0.9%). Most respondents 97.2% (n=313) reported receiving training in manual ventilation devices used in their clinical practice.

Inductive content analysis of free-text responses identified support for national standardisation of neonatal resuscitation training, concerns regarding programme delivery, competency assessment and instructor preparation. Respondents emphasised the importance of regular, simulation-based education, practical skills training (particularly for ventilation skills), and multidisciplinary team training. Barriers to training included cost, workforce constraints and limited access to training, particularly in rural settings. Participants also suggested linking training requirements to employment or professional compliance. New Zealand respondents described an existing standardised training and instructor accreditation framework while noting opportunities to strengthen compliance and participation in the programme.

### Barriers to Training

Half of respondents (n=160, 49.7%) reported no barriers to accessing neonatal resuscitation training. The most frequently reported barrier was clinical workload (n=100, 31.1%), followed by long course waiting times (n=61,18.9%) and a lack of protected study time (n=57, 17.7%). Geographical access and cost were less frequently reported barriers (Figure 2).

**Figure 2:**
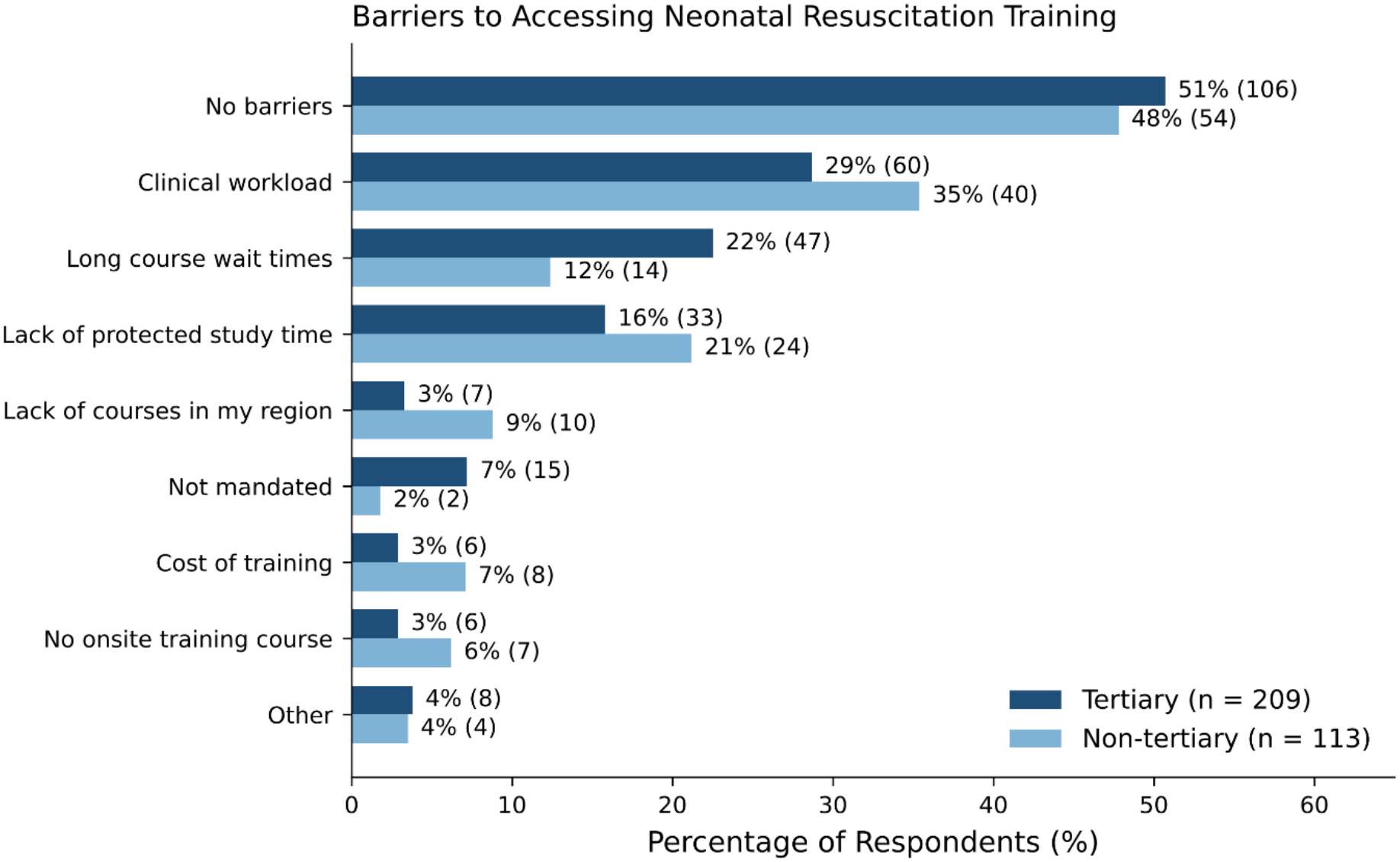
Barriers to accessing neonatal resuscitation training reported by respondents.

### Evaluation of Current Neonatal Resuscitation Training

Respondents’ suggestions for improving neonatal resuscitation training are summarised in Figure 3. More frequent training (n=122, 38%), scenario-based training (n=108, 34%) and additional hands-on training (n=89, 28%) were the most frequently suggested improvements.

**Figure 3:**
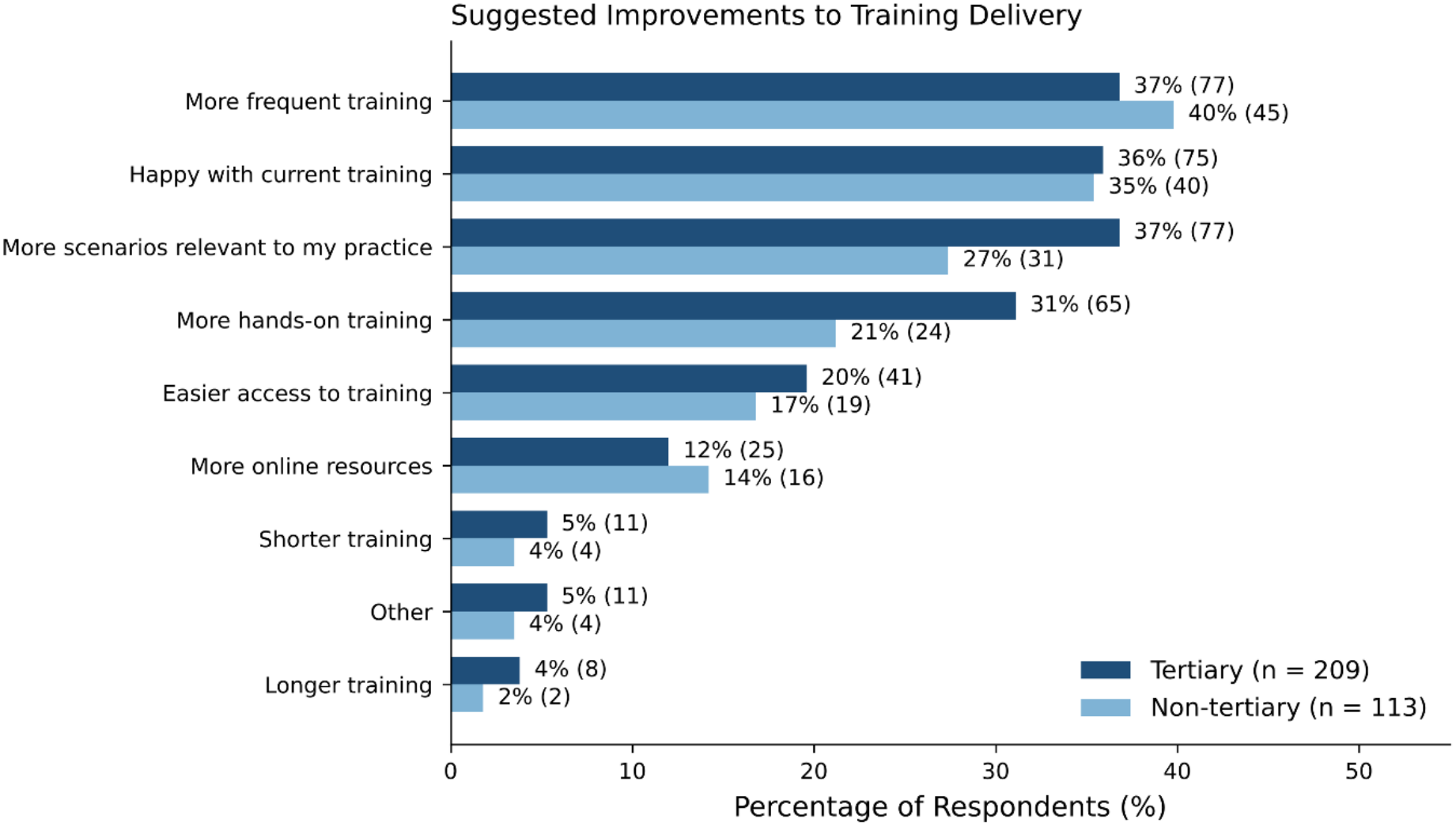
Improvements that could be made to training delivery.

Most respondents (276, 85.7%) perceived a need for, or benefit from, a standardised national neonatal resuscitation training programme. This view was shared by 263 (86.2%) Australian respondents and 13 (76.5%) New Zealand respondents.

## Discussion

This binational survey provides current insights into clinicians’ experiences of neonatal resuscitation training across Australia and New Zealand. While most clinicians reported positive training experiences and felt well prepared for clinical practice, discrepancies existed between recommended, required and desired training frequency. Respondents expressed strong support for greater national consistency and identified barriers to participation indicating opportunities to improve consistency, frequency, accessibility and clinical relevance of neonatal education.

Although neonatal resuscitation is often considered an infrequent event, particularly in non-tertiary centres, approximately 90% of both tertiary and non-tertiary clinicians in our survey reported performing neonatal resuscitation clinically within the preceding two years. These findings highlight that neonatal resuscitation is commonly encountered across all levels of care and support the need for ongoing high-quality training.

While most respondents reported that their training frequency met organisational requirements, only 55.0% reported participating in training at the annual or more frequent intervals recommended by ANZCOR.^8^ Additionally almost half indicated that they would value more frequent training than currently received. These findings highlight a discrepancy between recommended, required and desired training frequency.

Variation in training requirements may contribute, with New Zealand’s national programmes requiring training every two years despite the ANZCOR more frequent training recommendation. Previous studies have demonstrated that more frequent training intervals improve skill retention, competency and confidence, with low-dose high-frequency training associated with improved performance and maintenance of correct technique during patient care.^13 20 21^ Participants also highlighted a desire for training that was practical and relevant to their clinical environment, placing greater value on additional hands-on practice, multidisciplinary simulation and clinically relevant scenarios rather than changes to programme duration. Multidisciplinary simulation training has been shown to enhance teamwork, communication and clinical performance during neonatal resuscitation while opportunities to reinforce learning through structured debriefing and video review of clinical resuscitation events may further support skill development.^22 23^ These finding suggest that future neonatal resuscitation programmes should priorities frequent practical skills training rather than simply extending course duration.

Barriers to accessing neonatal resuscitation training remain common and may contribute to gaps in ongoing competency development. Participants in both tertiary and non-tertiary facilities identified clinical workload, lengthy course wait times and lack of protected study time as principal barriers to attendance were as geographical access and programme cost were reported less frequently. Similar barriers have been reported internationally, with a European survey identifying workload pressures, course costs, competing priorities and travel requirements as major impediments to participation.^24^ While respondents strongly supported greater national consistency in neonatal resuscitation training these findings suggest that standardisation alone is unlikely to address many of these barriers to participation. Workforce capacity, protected training time and training accessibility should be considered in future development of neonatal resuscitation education.

The findings of the current survey are consistent with those of our previous national survey of Australian educators and healthcare services involved in neonatal resuscitation training.^10^ A key finding in both surveys was strong support for a nationally standardised neonatal resuscitation training programme among clinicians (86.2% of Australian participants in the current survey) and educators (88.3% the previous survey)^10^ despite clinicians reporting positive training experiences and feeling well prepared for clinical practice. New Zealand respondents also supported standardisation (76.5%) despite the existence of a national programme, suggesting the standardisation alone may not address all training challenges. Similar patterns across the clinician and educator surveys suggest concerns regarding training variability are recognised by both providers and participants. Greater consistency in neonatal resuscitation education may represent an important area for future policy and educational development.

Recent ILCOR recommendations have placed greater emphasis on the use of ECG, supraglottic airway devices and video laryngoscopy during neonatal resuscitation. However, our findings suggest that clinical exposure and preparedness for these interventions may not yet reflect updated recommendations. Despite ECG being considered the most accurate method of heart rate assessment at birth, fewer than half of survey participants reported clinical use and many indicated it was not included in training. Reported clinical experience with supraglottic airway devices and video laryngoscopy was also limited, with preparedness for video laryngoscopy particularly low. These findings suggest that implementation may be constrained by equipment availability, faculty expertise and opportunities for clinical exposure. Although ILCOR recommendations reported limited evidence for or against the use of respiratory function monitors (RFM), a very small percentage of participants reported using an RFM clinically. While the survey did not assess training or clinical practice relating to umbilical cord management, this remains an important component of recent ILCOR recommendations.

This survey provides a description of current clinicians’ perspectives on neonatal resuscitation training in Australia and New Zealand. Several limitations should be considered when interpreting these findings. Participation from New Zealand was limited, possibly due to distribution through professional organisations with predominantly Australian memberships. Finally, findings are based on self-reported perceptions of training effectiveness and preparedness and may not accurately reflect objectively measured competence or clinical performance during neonatal resuscitation.

## Conclusion

Clinicians across Australia and New Zealand generally perceive current neonatal resuscitation training positively and feel well prepared for clinical practice following training. Despite this considerable variation exists in training delivery, frequency and educational practices. Strong support for greater national consistency highlights an opportunity to strengthen neonatal resuscitation education through standardised educational frameworks while addressing barriers to participation. Opportunities to allow and encourage frequent skills practice are likely to improve confidence and may result in better outcomes. Future work should focus on identifying strategies to improve training accessibility, consistency and sustainability of neonatal resuscitation education.

## Data Availability

All data produced in the present study are available upon reasonable request to the authors.

## Acknowledgements

The authors would like to acknowledge Kristina Hall, Krista Lowe and Hannah Skelton for reviewing study survey, providing valuable feedback on its content and design and assistance with compiling the educator contacts list.

We acknowledge funding support from a PhD Research Grant awarded by Cerebral Palsy Alliance (PHD04123) and Australian Government Research Training Program (RTP) Scholarship (N/A) awarded to Stephanie Morakeas. The funders had no role in study design, data collection, data analysis, data interpretation, or writing of the manuscript.

