## Supplementary Appendix 1 for "Clinician Perspectives on Neonatal Resuscitation Training in Australia and New Zealand: A Cross-Sectional Survey"

### Newborn Resuscitation Training Survey for Resuscitators

Dear Colleagues,

The PSANZ Newborn Resuscitation and Stabilisation Subcommittee (NR&S) recognises the critical role that effective newborn resuscitation practices play in improving neonatal outcomes.

Evidence from other jurisdictions demonstrates that standardised training programs significantly enhance the quality of resuscitation efforts, reduce variability in practice, and lead to better health outcomes for newborns. This survey represents a valuable step toward achieving similar advancements in our region.

In this survey we aim to gather knowledge on key aspects of newborn resuscitation, including current training practises and training experiences of clinical staff in Australia and New Zealand, with the ultimate goal of informing the development of a standardised newborn resuscitation training program.

Answering this anonymous survey will take up to 10 minutes.

Please note all questions are in regard to newborn resuscitation training only.

By participating you consent to the use of your response data for the study.

This research has been approved by Western Sydney Local Health District Human Research Ethics Committee (2025/ETH00068).

Thank you!

#### Section 1: Background

1. What country are you based in?

- ○ Australia
- ○ New Zealand

1a. If Australia, what state is your workplace based?

- ○ NSW
- ○ ACT
- ○ VIC
- ○ SA
- ○ WA
- ○ NT
- ○ QLD
- ○ TAS

2. If Australia, what type of neonatal site is your workplace?

Select all that apply

- ☐ Level 1 (Not planned maternity/neonatal service (NPS))
- ☐ Level 2 (newborns >=37 weeks)
- ☐ Level 3 (newborns >=34 weeks)
- ☐ Level 4 (newborns >=32 weeks)
- ☐ Level 5 (intensive care for critically ill newborns)
- ☐ Level 6 (neonatal surgical and medical subspecialty services)
- ☐ Uncertain

2. If New Zealand, what type of neonatal site is your workplace?
Select all that apply

- ☐ Not planned maternity/neonatal service
- ☐ Level 1 - Regular Nursery (newborns > 35 weeks minimum complications)
- ☐ Level 2 - Special Care (newborns > 34 weeks moderate complications)
- ☐ Level 2A/Plus (newborns > 28 weeks severe complications)
- ☐ Level 3 - Intensive care units, cardiac units or surgical units

3. What is your role?

- ○ Senior medical staff (consultant level)
- ○ Junior medical staff (residents, registrars and fellows)
- ○ Nursing staff
- ○ Midwifery staff
- ○ Other

---

3a. Please specify "other"

______________________________

---

3a. Please specify role:

- ○ Neonatologist
- ○ Paediatrician
- ○ Obstetrician
- ○ General Practitioner
- ○ Anaesthetist
- ○ Other

---

3b. Please specify role:

- ○ Paediatric trainee
- ○ Obstetric trainee
- ○ Other

---

3c. Please specify role:

- ○ Paediatric
- ○ General
- ○ Nurse practitioner
- ○ Other

#### Section 2: Education and Training

4. Is accreditation in neonatal resuscitation required at your site?

- ○ Yes
- ○ No
- ○ Unsure

---

5. What is the name of training program you last attended?

- ○ NeoResus
- ○ NRP - Neonatal Resuscitation Program
- ○ NLS - Newborn Life Support Training
- ○ NALS - Neonatal Advanced Life Support
- ○ Resus4Kids neopuff training
- ○ Other

---

5a. Please specify "other"

______________________________

---

6. How long was the last course you attended?

- ○ < 1 hr
- ○ 1-4 hrs
- ○ 4-8 hrs
- ○ Other

---

6a. Please specify "Other"

______________________________

---

7. How often do you receive newborn resucitation training?

- ○ < Once a year
- ○ Yearly
- ○ Every 2 years
- ○ Every 3 years
- ○ As required
- ○ No official requirement

8. Does the frequency of newborn resuscitation training you recieve match what is required by your institution?

○ Yes
○ No
○ Unsure

---

9. Would you value more frequent training?

○ Yes
○ No
○ Unsure

---

10. Do you experience any barriers accessing newborn resuscitation training?
Select all that apply

☐ No barriers
☐ No onsite training course
☐ Long wait times for attendance/infrequent courses
☐ Lack of courses in my region
☐ Lack of protected/study time to attend courses
☐ Clinical workload
☐ Cost of training
☐ Not mandated
☐ Other

---

10a. Please specify "other"

____________________

---

11. Does the training course require reading or course work prior to attendance?

○ Yes
○ No
○ Unsure

---

12. Who were the participants in the training program you attended:

○ Doctors / Nurse Practitioners
○ Nurses / Midwives
○ Both
○ Other

---

12a. Please specify "other"

____________________

---

13. Who facilitated the training program you attended?

○ Doctors / Nurse Practitioners
○ Nurses / Midwives
○ Both
○ Other

---

13a. Please specify "other"

____________________

#### Section 3: Clinical Practice and Training

14. In the last two years have you performed newborn resuscitation clinically?

○ Yes
○ No
○ Unsure

---

15. During the clinical resuscitation of a newborn have you performed manual ventilation using a:
Select all that apply

☐ Self-Inflating Bag
☐ T-Piece Resuscitator (eg. NeoPuff)
☐ Flow-inflating bag/Anesthesia bag
☐ Other

---

15a. Please specify "Other"

____________________

---

16. Is this the same manual ventilation device you recieved training on?

○ Yes
○ No
○ Unsure

---

16a. If 'yes', Do you feel your resuscitation training course prepared you to perform this?

- ○ Yes
- ○ No
- ○ Not included in training
- ○ Unsure

---

17. During clinical newborn resucitation have you applied ECG leads?

- ○ Yes
- ○ No
- ○ Unsure

---

17a. If 'yes', Do you feel your resuscitation training course prepared you to perform this?

- ○ Yes
- ○ No
- ○ Not included in training
- ○ Unsure

---

18. During a clinical resucitation have you inserted a supraglottic airway?

- ○ Yes
- ○ No
- ○ Unsure

---

18a. If 'yes', please list brand?

______________________________

---

18b. If 'yes', Do you feel your resuscitation training course prepared you to perform this?

- ○ Yes
- ○ No
- ○ Not included in training
- ○ Unsure

---

19. During clinical resuscitation have you used a video laryngoscope to perform intubation?

- ○ Yes
- ○ No
- ○ Unsure

---

19a. If 'yes', Do you feel your resuscitation training course prepared you to perform this?

- ○ Yes
- ○ No
- ○ Not included in training
- ○ Unsure

---

20. During clinical resuscitation have you inserted an umbilical venous catheter (UVC)?

- ○ Yes
- ○ No
- ○ Unsure

---

20a. If 'yes', Do you feel your resuscitation training course prepared you to perform this?

- ○ Yes
- ○ No
- ○ Not included in training
- ○ Unsure

---

21. During a clinical resuscitation have you inserted an Intraosseous (IO) access?

- ○ Yes
- ○ No
- ○ Unsure

---

21a. If 'yes', Do you feel your resuscitation training course prepared you to perform this?

- ○ Yes
- ○ No
- ○ Not included in training
- ○ Unsure

---

22. During clinical newborn resuscitation have you used a respiratory function monitor (RFM) to provide volume, leak or pressure measurement feedback during resuscitation (eg. ResusRight/Monivent/Laerdal QCPR Feedback)?

- ○ Yes
- ○ No
- ○ Unsure

22a. If 'yes', please specify brand (eg. ResusRight/Monivent/Laerdal QCPR Feedback)? ______________________________

---

22b. If 'yes', Do you feel your resuscitation training course prepared you to perform this?

- ○ Yes
- ○ No
- ○ Unsure

#### Section 4: Evaluation of Current Training Programs

23. How much do you think the last newborn resuscitation training course you attended prepared you to perform newborn resuscitation clinically? (1- poor to 5 - excellent)

- ○ 1 (poor)
- ○ 2 (fair)
- ○ 3 (good)
- ○ 4 (very good)
- ○ 5 (excellent)

---

24. How can your training program be improved?
Select all that apply

- ☐ More frequent
- ☐ Less frequent
- ☐ Longer
- ☐ Shorter
- ☐ Easier access
- ☐ More online resources
- ☐ More hands -on
- ☐ More scenarios relevant to my practice
- ☐ Happy as is
- ☐ Other

---

24a. Please specify "other" ______________________________

---

25. Do you see a need or benefit for a standardised national newborn resuscitation training program within Australia?

- ○ Yes
- ○ No
- ○ Unsure

---

26. We welcome any other comments: ______________________________
